# Primary Care Utilization Among Older Adults With Serious Mental Illness in Supportive Housing: Prevalence, Associations, and Outcomes

**DOI:** 10.64898/2026.12.26.26371520

**Authors:** Vedant N. Tapiavala, Rebecca Heller, Jonathan Werlin, Andrea Anderson, Timothy E. Burdick, Karen L. Fortuna

## Abstract

**Context:** Older adults with serious mental illness have increased co-morbid physical conditions and barriers to preventative care compared to the general population. While integrated primary care and behavioral health programs coordinating patient care improve rates of preventive screening, the prevalence and associations of primary care engagement among older adults with serious mental illness remain poorly understood.

**Methods:** This cross-sectional survey study included 528 older adults with serious mental illness from a supportive housing agency spanning three New York City boroughs. Predisposing factors, enabling factors, and needs were examined as potential correlates of primary care utilization, including frailty, functional decline, and accessibility.

**Findings:** The prevalence of primary care utilization was 81.4%. Length of supportive housing stay (in years, OR 1.07, 95% CI 1.02-1.12, p=0.005) and access to a phone (OR 3.36, 95% CI 1.84-6.13, p<0.001) were significantly associated with primary care utilization in this population. Longer time since the last dental visit (OR 0.172, 95% CI 0.083-0.356, p<0.001) was negatively associated with use of primary care services, and individuals with co-morbid substance use disorder (OR 0.39, 95% CI 0.23-0.65, p=0.011) were also less likely to utilize primary care. Primary care utilization was not associated with adverse events, such as hospitalizations and deaths.

**Conclusions:** Logistical accessibility and length of supportive housing stay may help older adults with serious mental illness utilize primary care. Creating targeted interventions for people with serious mental illness and substance use disorder and addressing issues of functional and logistical accessibility may increase utilization rates.

## Introduction

Older adults with serious mental illness (SMI; schizophrenia spectrum disorder, bipolar disorder, or major depressive disorder), have a reduced life expectancy of up to 30 years relative to the general population and are at increased risk of co-morbid physical health conditions.^1,2^ This risk increases with age due to metabolic changes, cumulative medication effects, and increasingly sedentary lifestyles.^3^

Primary care supports this population by providing preventative services,^4^ and patients with SMI view primary care as a cornerstone of health care.^5^ Additionally, primary care providers (PCPs) give support and information to patients and their families.^6^ However, people with SMI receive fewer primary care preventative screenings compared to the general population,^7,8^ and it is not known if the rate of these screenings are impacted in older adulthood. A recent report by the National Academies of Sciences, Engineering, and Medicine highlighted these inequities in primary care access and demonstrated the need for systemic solutions.^9^ Providing care where people “*live*, *work*, *and play*” may enhance primary care utilization rates by increasing accessibility.^10,11^ Supportive housing helps individuals focus on regaining stability and may enhance primary care access by offering on-site case management, transportation assistance, help scheduling appointments, and structured environments that reduce barriers to preventative and chronic care management.^12,13^ Such models also coordinate care with health homes, which integrate primary care with behavioral healthcare.^14^ In addition, improved access to primary care can lead to more equitable outcomes.^9^

The prevalence of primary care utilization in patients with SMI within supportive housing is unknown. This study examines a population of older adults with SMI residing in supportive housing to identify associations of individual, functional, and service-engagement characteristics with primary care utilization.

## Methods

### Study Design and Sample

The Bridge is a supportive housing agency in New York City serving three boroughs: Brooklyn, Manhattan, and the Bronx. In addition to providing housing, the Bridge offers residents resources to access medical care through local paratransit services, accompanying staff, or other funding. The Bridge determines the end of a resident’s participation based on individual circumstances. Common reasons for departure include serious medical issues, death, voluntary departure, nonpayment of rent, serious disturbances at the program, or a transfer to another agency housing program.

This organization offers its residents an annual survey, with informed consent and residents retaining the right to decline. Inclusion criteria included all of the following: (1) 55 years of age or older (due to reduced life expectancy among individuals with SMI); (2) diagnosed with SMI; and (3) receiving services from The Bridge. This study was approved by the Dartmouth-Hitchcock Medical Center Institutional Review Board and took place from July 1, 2024 to June 30, 2025. Respondents were classified as using primary care if they both self-reported (1) having a PCP and (2) visiting a PCP within the last 12 months.

### Conceptual Framework

A pre-specified, adapted version of Aday and Andersen’s framework for understanding access to medical care informed the study’s interpretations and guided the consideration of potential correlates of primary care utilization (Figure 1).^15^ Such variables involved predisposing factors, enabling factors, and needs.^15^

**Figure 1.**
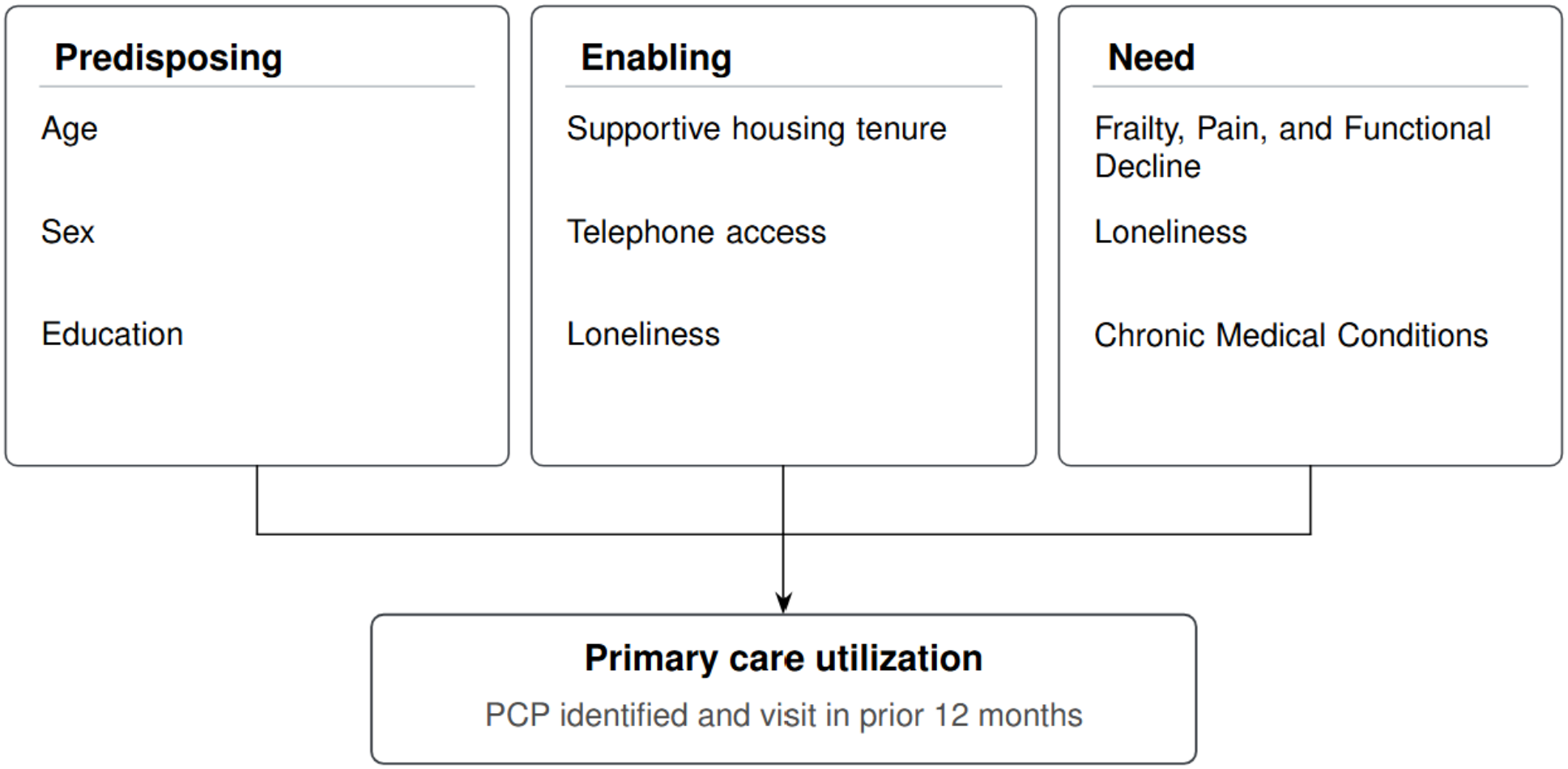
Adapted version of Aday and Anderson’s framework for healthcare utilization guiding the analysis of primary care utilization for older adults with serious mental illness. Variables were categorized as predisposing factors, enabling factors, or needs.

### Instruments

This cross-sectional survey included several domains, including functional decline, frailty, loneliness, food insecurity, and other psychosocial factors. Frailty was measured by the valid, ten-item Frailty Index for Elders (FIFE).^16^ The validated six-item Katz Index of Independence in Activities of Daily Living (ADLs) and eight-item Lawton Instrumental ADL Scales measured functional decline.^17,18^ Specifically, functional status was operationally defined as the sum of the Katz and Lawton scale scores. To measure loneliness, a shortened, three-item version^19^ of the validated UCLA Loneliness Scale was utilized.^20^ Items from the valid Home Safety Self-Assessment Tool and the comprehensive home fall hazard checklist, both reliable and valid instruments,^21–23^ were asked to examine home fall risks. The reliable and valid two-item US Household Food Insecurity Survey was used to assess food insecurity.^24^ Other questions included items asking respondents if they have a PCP, dental care, and homecare. Dental care was measured by the time since the last dental visit: “Within 1-6 months,” “6-12 months ago,” or “Over a year ago.” Length of stay was measured at the time of assessment. Substance use disorder (SUD) and alcohol use disorder (AUD) were operationally defined as the presence of an active SUD or AUD, respectively, within the 60 days preceding the survey.

### Study Participants

The annual survey from the Bridge was completed by 769 residents. Out of this sample, 202 participants were dropped from the analysis due to the absence of an SMI diagnosis. Five respondents were excluded since they did not answer at least one question necessary for ascertaining primary care utilization status, and 34 duplicate records were dropped, with the more recent survey retained. The final analytical sample consisted of 528 participants, of whom 489 were included in a companion manuscript on spirituality.^25^

### Primary Care Analysis by Demographics and Adverse Events

All analyses by demographics and adverse events were performed as complete-case analyses prior to imputation. Welch’s t-test was used for continuous variables’ associations with primary care utilization. Contingency tables were constructed for categorical variables, using the Pearson Chi-Square test or Fisher’s Exact Test, with a Monte Carlo simulation for larger tables. Categorical variables with fewer than ten observations were grouped into an Other/Unknown category. Statistical significance for all analyses were defined as a two-sided *p* ≤ 0.05.

Adverse events included falls, hospitalizations, and deaths. Falls were operationally defined as falling two times or more in the 12 months preceding the survey. Hospitalizations were operationally defined by the FIFE item, “Were you hospitalized in the last 3 months?”

### Exploratory Univariable Logistic Regression Models

Univariable, hypothesis-generating logistic regression models were constructed to examine the associations between primary care utilization and demographic variables; diagnoses; and behavioral, medical, and psychosocial factors. Complete-case analysis was performed due to the models’ exploratory nature. The Benjamini-Hochberg method was applied to correct for multiple comparisons.

### Hypothesis-Driven Logistic Regression

A series of multivariable logistic regression models were constructed in accordance with Figure 1. Model 1 solely included predisposing factors, while Model 2 added enabling factors representing access to primary care. Finally, Model 3 included predisposing factors, enabling factors, and needs.

Missing data for this model’s parameters were assessed using Little’s Missing Completely at Random test, which yielded a non-significant result (p=0.732); therefore, the missingness mechanism was unknown. Missingness ranged from 2.08% (functional decline) to 25.38% (years of education). Years of education was the sole parameter with greater than 5% missingness. Therefore, a supplementary logistic regression was performed to investigate education’s mechanism of missingness using the non-missing parameters of the hypothesis-driven regression. This model was non-significant (p=0.277), providing no evidence of systematic associations between missingness and the examined predictors.

Missing data was addressed using multiple imputation by chained equations^26^ using the *statsmodels* package in Python version 3.12.10.^27^ Imputation was performed using all Model 3 variables and the outcome of primary care utilization. Fifty imputed datasets were generated using predictive mean matching, Gaussian parameter perturbation, and five nearest neighbors with all fully observed model parameters and primary care utilization. Before imputation, 20 burn-in iterations were performed, with five subsequent iterations between saved datasets. Final binary logistic regression models were fitted separately to each imputed dataset, with parameter estimates pooled using Rubin’s rules.^28^

## Results

Table 1 presents characteristics of the sample, 81.4% of whom were classified as primary care users, by primary care utilization. The length of residents’ program stay was positively associated with primary care utilization (t=4.04; p<0.001). No significant association was observed between primary care utilization and the examined adverse events, including falls (χ^2^≈0; p=1.00), hospitalizations (χ^2^=1.26; p=0.26), and deaths (χ^2^≈0; p=1.00).

**Table 1.** Sample Demographic Characteristics and Adverse Events by Primary Care Utilization.

| **Characteristic** | **Overall**<br>N = 528 | **Uses Primary Care**<br>N = 430 (81.4%) | **Does Not Use Primary Care**<br>N = 98 (18.6%) | **p-value**<sup>a</sup> |
|---|---|---|---|---|
| **Age, years** (Standard Deviation) | 64.2 (6.3) | 64.3 (6.4) | 63.7 (5.8) | 0.32 |
| **Gender** |  |  |  | 0.22 |
| Male | 321 (60.8%) | 254 (59.1%) | 67 (68.4%) |  |
| Female | 184 (34.8%) | 157 (36.5%) | 27 (27.6%) |  |
| Other/Unknown | 23 (4.4%) | 19 (4.4%) | 4 (4.1%) |  |
| **Race<sup>b</sup>** |  |  |  |  |
| Black | 307 (58.1%) | 250 (58.1%) | 57 (58.2%) | 1.00 (df=1) |
| Euro American | 111 (21.0%) | 86 (20.0%) | 25 (25.5%) | 0.28 (df=1) |
| Latin American | 86 (16.3%) | 72 (16.7%) | 14 (14.3%) | 0.66 (df=1) |
| Other/Unknown | 36 (6.8%) | 33 (7.7%) | 3 (3.1%) | 0.16 (df=1) |
| **Ethnicity** |  |  |  | 0.62 (df=2) |
| Not Latin | 386 (73.1%) | 311 (72.3%) | 75 (76.5%) |  |
| Hispanic/Latin | 87 (16.5%) | 74 (17.2%) | 13 (13.3%) |  |
| Other/Unknown | 55 (10.4%) | 45 (10.5%) | 10 (10.2%) |  |
| **Marital Status** |  |  |  | 0.07 |
| Single | 415 (78.6%) | 343 (79.8%) | 72 (73.5%) |  |
| Divorced/Separated/Widowed | 98 (18.6%) | 78 (18.1%) | 20 (20.4%) |  |
| Married/Partnered | 15 (2.8%) | 9 (2.1%) | 6 (6.1%) |  |
| **Primary SMI Diagnosis** |  |  |  | 0.77 (df=2) |
| Schizophrenia Spectrum | 317 (60.0%) | 255 (59.3%) | 62 (63.3%) |  |
| Major Depressive Disorder | 123 (23.3%) | 102 (23.7%) | 21 (21.4%) |  |
| Bipolar Disorder | 88 (16.7%) | 73 (17.0%) | 15 (15.3%) |  |
| **Length of Program Stay, in Nights** (Standard Deviation) | 3302.4 (2261.5) | 3464.1 (2321.7) | 2592.7 (1822.4) | < 0.001 |
| **Program Type** |  |  |  | 1.00 (df=1) |
| Permanent/Supportive Housing | 489 (92.6%) | 398 (92.6%) | 91 (92.9%) |  |
| Single Room Occupancy | 39 (7.4%) | 32 (7.4%) | 7 (7.1%) |  |
| **Falls**, n = 527 | 78 (14.8%) | 63 (14.7%) | 15 (15.3%) | 1.00 (df=1) |
| **Hospitalizations**, n = 516 | 76 (14.7%) | 58 (13.8%) | 18 (18.9%) | 0.26 (df=1) |
| **Deaths** | 30 (5.7%) | 24 (5.6%) | 6 (6.1%) | 1.00 (df=1) |

<sup>a</sup> Pearson Chi-Square Test (degrees of freedom in parentheticals) and Welch’s t-test were used for categorical and continuous variables, respectively. Unadjusted p-values are shown in the table, with 10 tests performed. The sole significant association remained significant after Bonferroni correction.
<sup>b</sup> Pearson Chi-Square Test was applied separately for race since individuals may identify with multiple racial groups.

Exploratory univariable logistic regression analyses identified several accessibility-related and psychosocial factors associated with primary care utilization (Figure 2). Time since a participant’s last dental visit (odds ratio [OR] 0.172, 95% CI 0.083-0.356, False Discovery Rate (FDR)-adjusted p-value < 0.001, n=407) was negatively associated with primary care utilization, indicating that individuals with more recent dental visits were more likely to access primary care. Both the ability to use a telephone (OR 3.55, 95% CI 2.00-6.30, FDR-adjusted p-value < 0.001, n=522) and access to a phone (OR 6.28, 95% CI 2.13-18.54, FDR-adjusted p-value < 0.001) were associated with increased odds of using primary care. SUD (OR 0.39, 95% CI 0.23-0.65, FDR-adjusted p-value = 0.011) and AUD (OR 0.35, 95% CI 0.19-0.62, FDR-adjusted p-value = 0.011) were associated with reduced odds of primary care utilization. An association between participation in a spirituality community and primary care utilization was nominally significant (OR 2.22, 95% CI 1.27-3.90, p = 0.005); however, that association did not persist following FDR correction (FDR-adjusted p-value = 0.085).

**Figure 2.**
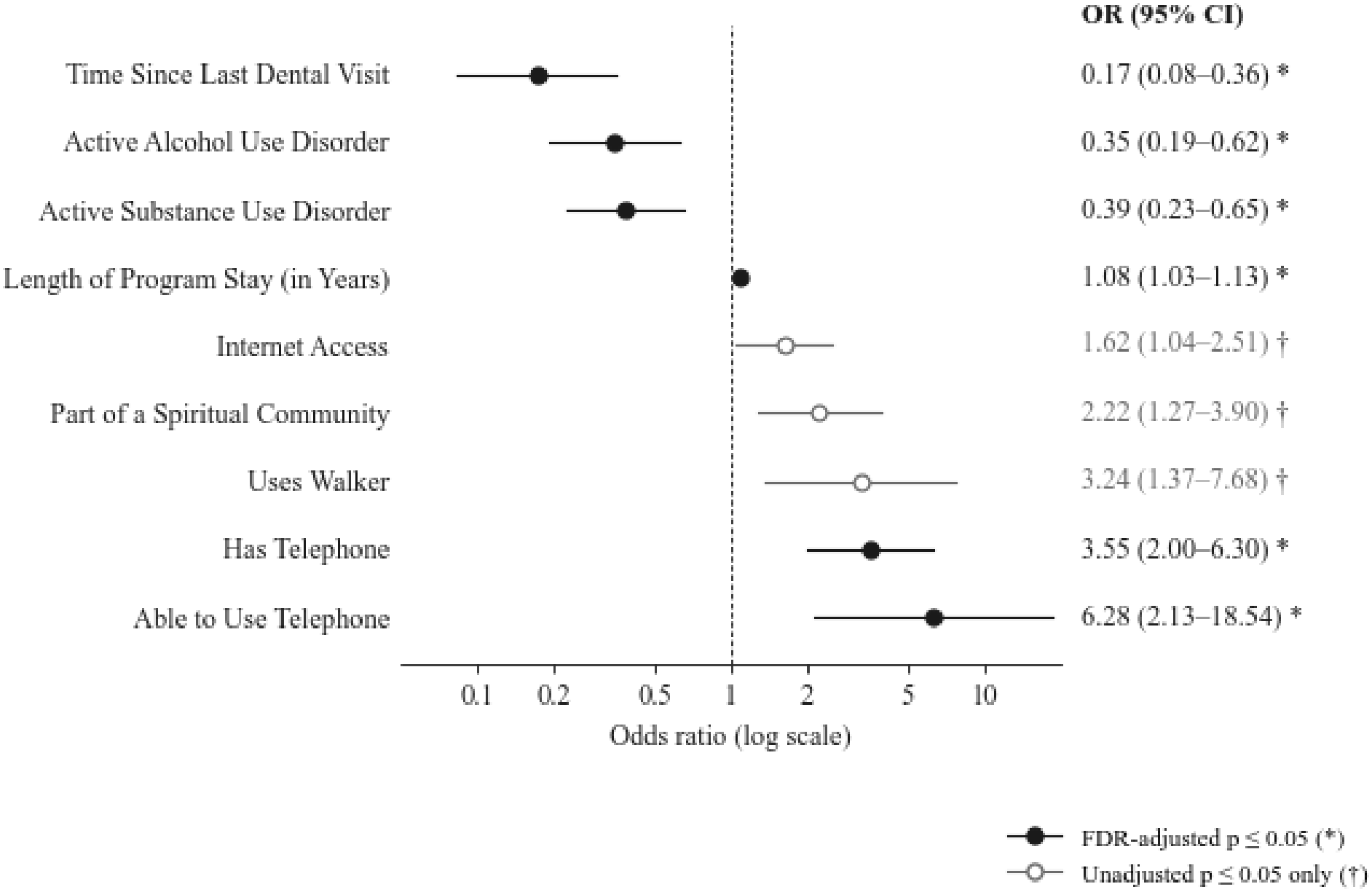
Selected exploratory univariable logistic regression associations with primary care utilization. Forest plot indicates odds ratios and 95% confidence intervals, along with indications of nominal and FDR-adjusted significance.

Three nested logistic regression models were constructed to predict primary care utilization. In Model 1, no statistically significant associations were observed between primary care utilization and predisposing factors, including age (OR 1.02, 95% CI 0.98-1.06, p = 0.35), education (OR 1.07, 95% CI 0.97-1.18, p = 0.19), and gender (OR 0.67, 95% CI 0.41-1.10, p = 0.11). Odds ratios for predisposing factors remained similar upon adding enabling factors in Model 2. Within Model 2, access to a phone (OR 3.46, 95% CI 1.91-6.20, p < 0.001) and each additional year of program stay was associated with higher odds of primary care utilization (OR 1.07, 95% CI 1.02-1.12, p = 0.004). The phone (OR 3.36, 95% CI 1.84-6.13, p < 0.001) and program stay (OR 1.07, 95% CI 1.02-1.12, p = 0.005) associations remained similar in Model 3 (Figure 3), which adjusted for needs. Needs were not significantly associated with primary care utilization.

**Figure 3.**
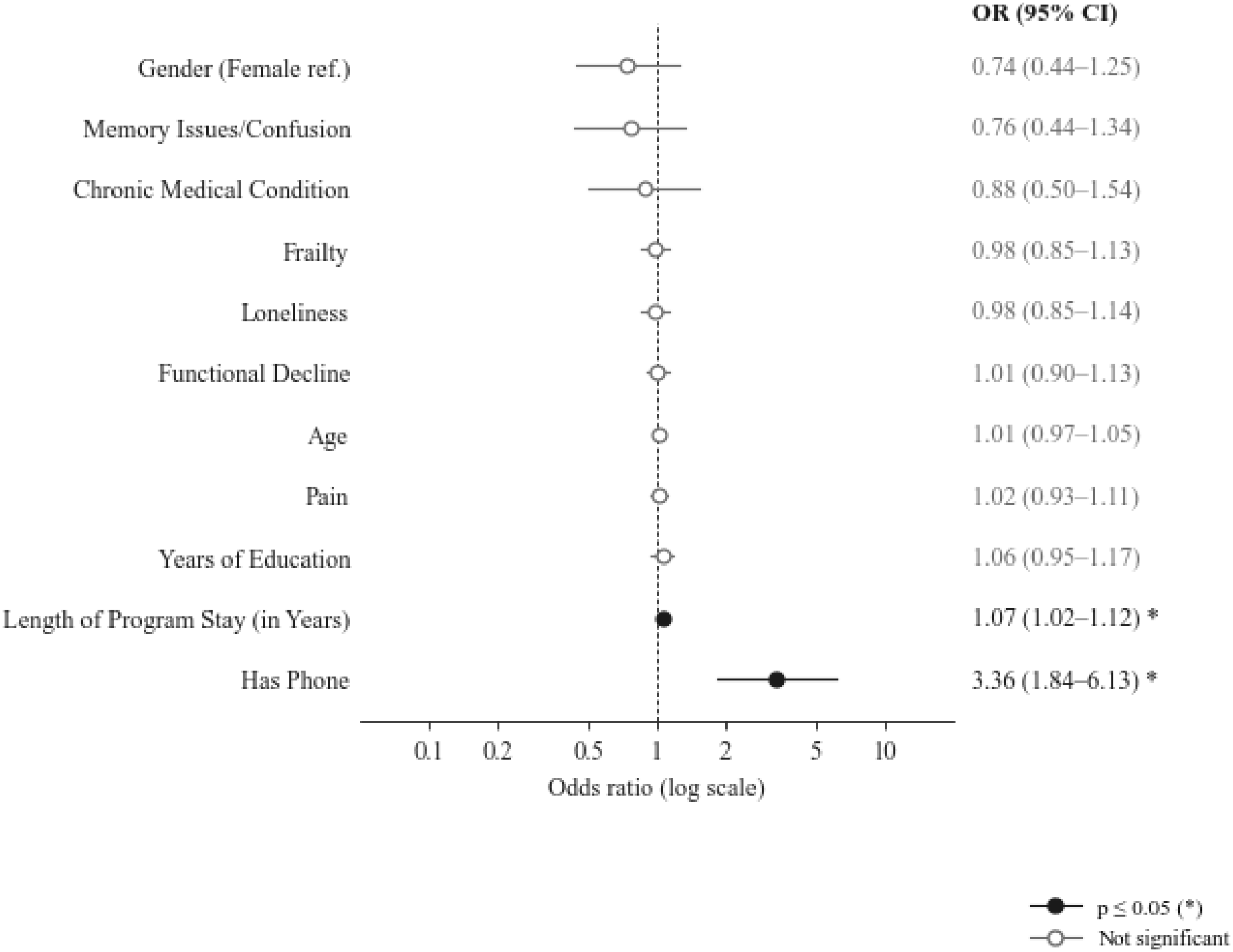
Hypothesis-driven logistic regression associations with primary care utilization based on Aday and Andersen’s framework including predisposing factors, enabling factors, and needs.

## Discussion

This study examined the prevalence of primary care utilization, alongside its associated factors in older adults with SMI. While there was a high observed prevalence of primary care utilization in this population of 81.4%, this rate remains lower than in the general population.

Phone access and length of stay in supportive housing were found to be positively associated with primary care utilization in this population. Exploratory analyses additionally revealed associations with co-morbid SUD and AUD, time since a resident’s last dental visit, and the ability to use a telephone. There were no observed significant associations between primary care utilization and adverse outcomes like hospitalizations and deaths. Still, these associated factors enable researchers, clinicians, and policymakers to identify potential future targeted interventions.

The prevalence of primary care utilization in this sample of older adults with SMI was 81.4%. Notably, this rate is lower than that for the general older adult population, of which 93.6% have a usual source of primary care.^29^ This difference in primary care utilization may suggest the need for increased policy or nonprofit focuses on providing individuals with SMI with resources improving accessibility to primary care. Adding to such gaps, many adults with SMI also rely on Medicaid for integrated care. Therefore, the 2025 “One Big Beautiful Bill Act,” which phases out federal Medicaid expansion incentives and shifts more financial responsibility to the states, may lead to eligibility cuts, reduced covered services, or lower provider reimbursement. These policy shifts could destabilize access for people with SMI, especially older adults, worsening accessibility-driven health inequities.

Phone access and the ability to use a telephone were consistently associated with primary care utilization in older adults with SMI. Phones may help facilitate appointment scheduling, reminders, communication, care coordination, and follow-up in this population. In addition, telemedicine, where phone access and usability may directly facilitate appointments, is common among those with SMI.^30^ While this study did not directly measure telemedicine utilization within this population, aligning beneficiaries with telemedicine may offer a data-driven, cost-effective strategy to improve primary care utilization among older adults with SMI. Future research should examine if telemedicine may represent a reliable intervention for supportive housing agencies and other community-based organizations to improve healthcare engagement. With Medicaid waiver programs, such as 1115 demonstration and HCBS waivers, emphasizing in-home care coordination and cost containment for high-need populations, such low-cost interventions are increasingly important.

The length of a resident’s stay in supportive housing is consistently associated with primary care utilization. This relationship persisted after adjusting for needs, with each additional year of supportive housing tenure associated with a 7% increase in the odds of primary care utilization. This association is consistent with supportive housing programs’ focus on providing both housing and stability, facilitating older adults with SMI to more frequently utilize primary care. Residents may then be better positioned to shift their attention toward preventive health care needs, consistent with addressing the safety level within Maslow’s hierarchy of needs.^31^ Supportive housing may also improve access to medical resources, and improved supportive housing funding may lead to primary care uptake in this population.^32^

Time since a patient’s last dental visit was also associated with primary care utilization.

Dental and primary care utilization may have similar predictors, with older adults with SMI possibly visiting both at similar times. Additionally, patients with SMI face similar logistical challenges to obtaining dental care,^33^ and the association between dental and primary care may indicate that interventions targeting one may have relevance to the other. Thus, dental care can serve as an indicator of access to primary care, and conversely, primary care access may reflect dental care engagement. Dentists can also identify uncontrolled diabetes, hypertension, and heart disease, which may prompt primary care referrals, leading supportive housing agencies to consider systematic partnerships to dentistry.^34^

Older adults with co-morbid SMI and SUD or AUD were less likely to utilize primary care compared to individuals with SMI alone. This finding reinforces the importance of models focused on populations with co-morbid SUD and SMI, such as sober living homes^35^; however, few primary care interventions exist within these locations.^36^ Prior research has noted increased emergency department visits among this population,^37^ which may indicate a shift toward more acute healthcare utilization reflective of reduced engagement with primary care services. Overall, these findings together emphasize the need for targeted interventions for those with co-morbid SMI and SUD or AUD.

Primary care utilization was not associated with adverse events in older adults with SMI. While primary care services for individuals with SMI can improve quality of life and overall health,^38^ there were no associations with falls, hospitalizations, or deaths. Importantly, this does not establish absence of benefit. In the general population, older adults using primary care have lower rates of hospitalizations, reduced mortality, and earlier identification of chronic disease compared to older adults who do not use primary care.^39–41^ However, SMI may attenuate primary care’s expected benefits. Major polypharmacy and cognitive impairment associated with SMI may affect these outcome measures. Alternatively, PCPs and the interprofessional workforce supporting primary care may need more resources and/or training in supporting patients with SMI with chronic disease self-management,^42^ and prior national physician surveys indicate that more coordinated care between PCPs and mental health specialists may improve quality of care.^43^ Identifying the needed programs and services that maximize primary care’s health benefit for people with SMI, similar to the general population, has the potential to also produce lower rates of hospitalizations, reduced mortality, and earlier identification of chronic disease. Federal funding, through organizations such as the National Institutes of Health and Agency for Healthcare Research and Quality, focuses on advancing primary care for vulnerable populations, such as older adults with SMI, to optimize healthcare delivery services for populations that may not receive the same benefit of primary care as the general population.

Primary care in older adults with SMI is shaped by structural stability and functional access. Although primary care utilization was not associated with hospitalizations or mortality in this study, it still represents an important marker of healthcare engagement in a population with increased medical risk. This study’s findings highlight opportunities for targeted interventions using housing and access-related indicators.

### Limitations

This study’s data comes from a single urban agency, limiting generalizability to rural populations. Self-reported measures presented in this study risk recall or social desirability bias, and respondents may have been unsure about which doctors count as PCPs. However, prior research indicates that self-reported measures are appropriate for older adults with SMI.^44^ Without administrative comparisons, we could not develop nonresponse weights or characterize the effects of nonresponse bias. We did not collect data on particular primary care services or if clinics offered primary and dental care. Additionally, this study operationally defined primary care utilization as having a PCP and visiting a PCP within the prior 12 months, a definition that may differ from other studies. Finally, this cross-sectional study allows for limited causal inference, including of the effects of supportive housing, where the reverse relationship, with individuals more likely to use primary care also more likely to stay in supportive housing, may also be true. Longitudinal research is needed to examine supportive housing’s causal relationship with primary care utilization. Still, this is the first study to find primary care utilization’s prevalence and associated factors and describe supportive housing models’ utility for primary care for racially and ethnically diverse older adults with SMI.

## Conclusion

This study finds an important relationship between the length of program stay in supportive housing and the utilization of primary care among racially and ethnically diverse older adults with SMI. Supportive housing and access to telephones for this population may improve primary care uptake. Notably, primary care use is not associated with adverse event outcomes for older adults with SMI, with future research needed to investigate its potential for improving patient-centered outcomes such as quality of life. Targeted interventions by agencies and policymakers should prioritize individuals with low functional and logistical accessibility to primary care utilization.

## Acknowledgments

None

## Data Availability Statement

The datasets analyzed during the study are available from the corresponding author on reasonable request.

## Abbreviations

ADL: Activity of Daily Living
AUD: Alcohol Use Disorder
FDR: False Discovery Rate
FIFE: Frailty Index for Elders
OR: Odds Ratio
PCP: Primary Care Provider
SMI: Serious Mental Illness
SUD: Substance Use Disorder

## References

1. Fortuna KL, Lebby S, Geiger P, et al. Lived Experience–Led Research Agenda to Address Early Death in People With a Diagnosis of a Serious Mental Illness: A Consensus Statement. JAMA Netw Open. 2023;6(5):e2315479. doi:10.1001/jamanetworkopen.2023.15479

2. Iturralde E, Slama N, Kline-Simon AH, Young-Wolff KC, Mordecai D, Sterling SA. Premature mortality associated with severe mental illness or substance use disorder in an integrated health care system. General Hospital Psychiatry. 2021;68:1–6. doi:10.1016/j.genhosppsych.2020.11.002

3. De Hert M, Schreurs V, Vancampfort D, Van Winkel R. Metabolic syndrome in people with schizophrenia: a review. World Psychiatry. 2009;8(1):15–22. doi:10.1002/j.2051-5545.2009.tb00199.x

4. Crawford MJ, de Jonge E, Freeman GK, Weaver T. Providing continuity of care for people with severe mental illness. Soc Psychiatry Psychiatr Epidemiol. 2004;39(4):265–272. doi:10.1007/s00127-004-0732-x

5. Lester H, Tritter JQ, Sorohan H. Patients’ and health professionals’ views on primary care for people with serious mental illness: focus group study. Published online May 12, 2005. doi:10.1136/bmj.38440.418426.8F

6. Oud MJ, Schuling J, Slooff CJ, Groenier KH, Dekker JH, Meyboom-de Jong B. Care for patients with severe mental illness: the general practitioner’s role perspective. BMC Fam Pract. 2009;10(1):29. doi:10.1186/1471-2296-10-29

7. Murphy KA, Stone EM, Presskreischer R, McGinty EE, Daumit GL, Pollack CE. Cancer Screening Among Adults With and Without Serious Mental Illness: A Mixed Methods Study. Medical Care. 2021;59(4):327. doi:10.1097/MLR.0000000000001499

8. Linz S, Jerome-D’Emilia B. Barriers and Facilitators to Breast Cancer Screening for Women With Severe Mental Illness. J Am Psychiatr Nurses Assoc. 2024;30(3):576–589. doi:10.1177/10783903221140600

9. National Academies of Sciences, Engineering, and Medicine; Health and Medicine Division; Board on Health Care Services; Committee on Implementing High-Quality Primary Care. Implementing High-Quality Primary Care: Rebuilding the Foundation of Health Care. (Robinson SK, Meisnere M, Phillips RL, McCauley L, eds.). National Academies Press (US); 2021. Accessed December 12, 2025. http://www.ncbi.nlm.nih.gov/books/NBK571810/

10. Lichstein JC, Domino ME, Beadles CA, et al. Use of Medical Homes by Patients With Comorbid Physical and Severe Mental Illness. Medical Care. 2014;52:S85. doi:10.1097/MLR.0000000000000025

11. Young AS, Chang ET, Cohen AN, et al. The Effectiveness of a Specialized Primary Care Medical Home for Patients with Serious Mental Illness. J GEN INTERN MED. 2022;37(13):3258–3265. doi:10.1007/s11606-021-07270-x

12. Barker LC, Lee-Evoy J, Butt A, et al. Delivering collaborative mental health care within supportive housing: implementation evaluation of a community-hospital partnership. BMC Psychiatry. 2022;22(1):36. doi:10.1186/s12888-021-03668-3

13. Kakuma R, Hamilton B, Brophy L, Minas H, Harvey C. Models of Care for People with Severe and Enduring Mental Illness: An Evidence Check Rapid Review Brokered by the Sax Institute. NSW Ministry of Health; 2017.

14. Fortuna KL, Heller R, Crowe-Cumella H, Bohm A. Estimates of Gaps in Supportive Housing Among Racially and Ethnically Diverse Older Adults with Serious Mental Illness in New York City Boroughs: Manhattan, Bronx, and Brooklyn. The American Journal of Geriatric Psychiatry. 2023;31(8):559–567. doi:10.1016/j.jagp.2023.04.006

15. Aday LA, Andersen R. A Framework for the Study of Access to Medical Care. Health Serv Res. 1974;9(3):208–220.

16. Tocchi C, Dixon J, Naylor M, Jeon S, McCorkle R. Development of a frailty measure for older adults: the frailty index for elders. J Nurs Meas. 2014;22(2):223–240. doi:10.1891/1061-3749.22.2.223

17. Katz S, Ford AB, Moskowitz RW, Jackson BA, Jaffe MW. Studies of Illness in the Aged: The Index of ADL: A Standardized Measure of Biological and Psychosocial Function. JAMA. 1963;185(12):914–919. doi:10.1001/jama.1963.03060120024016

18. Graf C. The Lawton Instrumental Activities of Daily Living Scale. AJN The American Journal of Nursing. 2008;108(4):52. doi:10.1097/01.NAJ.0000314810.46029.74

19. Hughes ME, Waite LJ, Hawkley LC, Cacioppo JT. A Short Scale for Measuring Loneliness in Large Surveys. Res Aging. 2004;26(6):655–672. doi:10.1177/0164027504268574

20. Russell DW. UCLA Loneliness Scale (Version 3): Reliability, Validity, and Factor Structure. Journal of Personality Assessment. 1996;66(1):20–40. doi:10.1207/s15327752jpa6601_2

21. Park E, Jang I. Development of the Home Fall Prevention Checklist for Community-dwelling Older Adults. The Journal of the Korea Contents Association. 2013;13(5):354–365. doi:10.5392/JKCA.2013.13.05.354

22. Tomita MR, Saharan S, Rajendran S, Nochajski SM, Schweitzer JA. Psychometrics of the Home Safety Self-Assessment Tool (HSSAT) to prevent falls in community-dwelling older adults. Am J Occup Ther. 2014;68(6):711–718. doi:10.5014/ajot.2014.010801

23. Ziebart C, Dewan N, MacDermid J. Content validity of the comprehensive home fall hazard checklist, an observational study. Medicine (Baltimore). 2022;101(47):e31781. doi:10.1097/MD.0000000000031781

24. Blumberg SJ, Bialostosky K, Hamilton WL, Briefel RR. The effectiveness of a short form of the Household Food Security Scale. Am J Public Health. 1999;89(8):1231–1234. doi:10.2105/AJPH.89.8.1231

25. Tapiavala V, Morales S, Heller R, Werlin J, Fortuna K. Pain, Frailty, and Substance Use as Predictors of Spirituality and Religiosity in Older Adults with Serious Mental Illness. Community Ment Health J. Published online August 13, 2026. doi:10.1007/s10597-026-01707-5

26. Buuren S van. Flexible Imputation of Missing Data, Second Edition. 2nd ed. Chapman and Hall/CRC; 2018. doi:10.1201/9780429492259

27. Schouten RM, Zamanzadeh D, Singh P. pyampute: a Python library for data amputation. Published online August 1, 2022. doi:10.25080/majora-212e5952-03e

28. Rubin DB. Multiple Imputation for Nonresponse in Surveys. John Wiley & Sons; 2004.

29. Zhong A, Amat MJ, Wolfson EA, Phillips RS, Schonberg MA. Primary Care Associated with Improved Life Expectancy in Older US Adults: A Retrospective Cohort Study of National Survey Data. J Gen Intern Med. 2026;41(11):3032–3040. doi:10.1007/s11606-025-10105-8

30. Wilcock AD, Huskamp HA, Busch AB, et al. Use of Telemedicine and Quality of Care Among Medicare Enrollees With Serious Mental Illness. JAMA Health Forum. 2023;4(10):e233648. doi:10.1001/jamahealthforum.2023.3648

31. Maslow AH. A theory of human motivation. Psychological Review. 1943;50(4):370–396. doi:10.1037/h0054346

32. Schneiderman JU, Nedjat-Haiem F, Rivera D, Pérez Jolles M. Nurse and case manager views on improving access and use of healthcare for adults living in permanent supportive housing. Research in Nursing & Health. 2022;45(2):218–229. doi:10.1002/nur.22193

33. Bjørkvik J, Henriquez Quintero DP, Vika ME, Nielsen GH, Virtanen JI. Barriers and facilitators for dental care among patients with severe or long-term mental illness. Scandinavian Journal of Caring Sciences. 2022;36(1):27–35. doi:10.1111/scs.12960

34. Creanor S, Millward BA, Demaine A, et al. Patients’ attitudes towards screening for diabetes and other medical conditions in the dental setting. Br Dent J. 2014;216(1):E2–E2. doi:10.1038/sj.bdj.2013.1247

35. Donesky D. Housing as Palliative Care for People With SUD and SMI Dual Diagnosis. Journal of Pain and Symptom Management. 2025;69(5):e443. doi:10.1016/j.jpainsymman.2025.02.055

36. Tranberg K, Colnadar B, Nielsen MH, Hjorthøj C, Møller A. Interventions targeting patients with co-occuring severe mental illness and substance use (dual diagnosis) in general practice settings – a scoping review of the literature. BMC Prim Care. 2024;25(1):281. doi:10.1186/s12875-024-02504-3

37. Kêdoté MN, Brousselle A, Champagne F. Use of health care services by patients with co-occurring severe mental illness and substance use disorders. Ment Health Subst Use. 2008;1(3):216–227. doi:10.1080/17523280802274886

38. Planner C, Gask L, Reilly S. Serious Mental Illness and the Role of Primary Care. Curr Psychiatry Rep. 2014;16(8):458. doi:10.1007/s11920-014-0458-8

39. Nyweide DJ, Anthony DL, Bynum JPW, et al. Continuity of Care and the Risk of Preventable Hospitalization in Older Adults. JAMA Intern Med. 2013;173(20): 10.1001/jamainternmed.2013.10059. doi:10.1001/jamainternmed.2013.10059

40. Sawicki OA, Mueller A, Klaaßen-Mielke R, et al. Strong and sustainable primary healthcare is associated with a lower risk of hospitalization in high risk patients. Sci Rep. 2021;11(1):4349. doi:10.1038/s41598-021-83962-y

41. Maarsingh OR, Henry Y, van de Ven PM, Deeg DJ. Continuity of care in primary care and association with survival in older people: a 17-year prospective cohort study. Br J Gen Pract. 2016;66(649):e531–e539. doi:10.3399/bjgp16X686101

42. Fortuna KL, DiMilia PR, Lohman MC, et al. Systematic Review of the Impact of Behavioral Health Homes on Cardiometabolic Risk Factors for Adults With Serious Mental Illness. Psychiatric Services. 2020;71:57–74. doi:10.1176/appi.ps.201800563

43. McGinty EE, Stone EM, Daumit GL. Serious Mental Illness in Primary Care: a National Physician Survey. J Gen Intern Med. 2021;36(3):833–835. doi:10.1007/s11606-020-05950-8

44. Patterson TL, Semple SJ, Shaw WS, et al. SElf-reported social functioning among older patients with schizophrenia. Schizophrenia Research. 1997;27(2):199–210. doi:10.1016/S0920-9964(97)00078-9

